# Snakebite, care-seeking and antivenom use among women and men in Nigeria: Evidence from the 2024 Nigeria Demographic and Health Survey

**DOI:** 10.64898/2026.12.04.26369649

**Authors:** Margaret Akpan, Omosivie Maduka, Chidinma Judith Opara

## Abstract

Snakebite envenoming is a neglected tropical disease that kills and disables many people in sub-Saharan Africa, yet estimates for Nigeria come almost entirely from hospital records, which miss victims who never reach care. This study estimated the national prevalence of self-reported snakebite among Nigerian adults, described who is bitten, and examined whether victims sought care, reached a formal health facility and received antivenom, with attention to inequalities by household wealth and place of residence. We analysed nationally representative data from the 2024 Nigeria Demographic and Health Survey, covering 39,050 women aged 15–49 years and 12,204 men aged 15–59 years, accounting for the complex sample design. Overall, 0.67% of adults reported a snakebite in the preceding 12 months: 1.00% of men and 0.36% of women. Prevalence was highest in the North East (1.10%) and lowest in the South West (0.31%). After adjustment, men had 2.6 times and rural residents 2.1 times the odds of being bitten, whereas the richest households had about one-third the odds of the poorest. Of the 301 people bitten, 64.6% sought care, but only 29.1% reached a public, private or faith-based health facility. Victims in the richest households were 2.4 times as likely as those in the poorest to use a facility (49.3% versus 20.5%). Among those who sought care, 77.8% reported receiving antivenom, but this includes many treated outside facilities and is probably overstated; 26.9% of all victims both reached a facility and reported receiving antivenom. Snakebite in Nigeria falls most heavily on men, rural residents and poorer households, and the main gap in care lies between deciding to seek help and reaching a facility able to treat. Halving snakebite deaths and disabilities by 2030 will require directing victims to facilities that hold antivenom and retaining snakebite questions in future national surveys.

## Introduction

Snakebite envenoming is a life-threatening condition that disproportionately affects rural communities in tropical countries [1]. In 2017, the WHO reinstated it on the list of highest priority neglected tropical diseases [2]. Its 2019 strategy aims to halve snakebite-related deaths and disabilities by 2030 through community engagement, access to safe and effective treatment, stronger health systems, and improved data [3,4].

The global burden is substantial and unevenly distributed. Global analyses indicate that most deaths occur in South Asia and sub-Saharan Africa [5,6], while mapping studies show that people at greatest risk of exposure to venomous snakes are often those with the least access to effective care [7]. Modelled estimates across 41 sub-Saharan African countries indicate a substantial burden of envenoming, death, and disability, with West Africa particularly affected [8].

These estimates rely predominantly on hospital records, which tend to undercount cases. Community-based studies in Cameroon and Mozambique found that most bites are not recorded in healthcare facility data [9,10]. India’s nationally representative mortality study demonstrated how the findings differ when the population, rather than hospitals, serves as the point of reference [11]. Household surveys in Cameroon, Ghana, and Kenya have also documented who is bitten and where victims seek assistance [12–14].

Outcomes are determined by the care received following a bite. Many victims initially seek assistance from traditional healers or informal carers for reasons including cost, distance, beliefs, and trust [15–17]. Snakebite also disproportionately affects farming households, which are least able to absorb lost income or treatment costs [18]. Although antivenom is an effective treatment, its availability in sub-Saharan Africa is constrained by high prices, weak procurement systems, inadequate distribution, and products of uncertain quality [19–22].

Two disagreements run through this literature. First, burden estimates diverge widely depending on their source: modelled and facility-based figures [5,8] are difficult to reconcile with community surveys that report far higher incidence [9,10], and without population data for individual countries it is unclear which is closer to reality. Second, some studies attribute low use of formal care mainly to demand-side factors, such as beliefs about snakebite and trust in traditional healers [15–17], while others attribute it to supply-side failures, such as antivenom stockouts and untrained staff [20,22,23]. The two explanations imply different interventions, and data that follow victims from the bite to treatment are needed to weigh them.

Nigeria is among the countries most affected by snakebite in West Africa, yet no nationally representative estimates exist of the number of people bitten or of the care they receive. The 2024 Nigeria Demographic and Health Survey (NDHS) asked women and men about snakebite, care-seeking and antivenom. Using these data, this study estimated the prevalence of self-reported snakebite in the preceding 12 months and its sociodemographic distribution; assessed care-seeking, formal facility use and antivenom receipt; identified factors associated with these outcomes; and measured socioeconomic and urban–rural inequalities in access to facility care and antivenom. On the basis of clinical and community studies, we expected snakebite to be concentrated among rural, poorer and male adults, and facility use to be lowest among the poorest victims. The survey addressed all these aims, providing national estimates of snakebite and care after a bite in Nigeria and locating the principal gap between the decision to seek care and arrival at a health facility.

## Materials and methods

### Ethics statement

The NDHS protocol was approved by the National Health Research Ethics Committee of Nigeria and the ICF Institutional Review Board [24], and all respondents provided oral informed consent, documented by the interviewer’s signature. Approval to use the anonymised datasets was obtained from the DHS Program. No additional ethical approval was required for this secondary analysis. The study is reported in accordance with the STROBE statement for cross-sectional studies (S1 Checklist)

### Study design and data source

This is a cross-sectional secondary analysis of data from the 2024 NDHS, implemented by the Federal Ministry of Health and Social Welfare and the National Population Commission with technical support from ICF [24]. Data were collected between 1 December 2023 and 7 May 2024 using a stratified, two-stage cluster sampling design comprising 74 strata. Of the 1,400 selected clusters (701 urban and 699 rural), 1,380 were successfully completed, with 30 households selected per cluster. All women aged 15–49 years in the selected households were eligible to participate, while men aged 15–59 were eligible in the one-third subsample of households selected for the men’s survey. Response rates were 98.7% among women and 98.2% among men. The women’s individual recode (NGIR8BFL) and men’s recode (NGMR8BFL) files were used.

### Study population

All 39,050 women and 12,204 men interviewed were included (n = 51,254). No respondent had a missing or “don’t know” response to the snakebite, care-seeking, source-of-care or antivenom items or to any explanatory variable, so all analyses used complete data and no imputation was needed. Analyses of care after the bite were restricted to the 301 respondents reporting a snakebite, and analyses of antivenom receipt to the 201 who sought care. The sample size was fixed by the NDHS design, which was powered for national and state-level indicators rather than for snakebite; no study-specific sample size calculation was performed, and the precision of each estimate is conveyed by its confidence interval.

### Outcome variables

The snakebite item asked respondents whether they had been bitten by a snake within the last 12 months. The resulting estimate is a 12-month period prevalence of reported snakebite. Outcome definitions and source variables are summarised in Table 1.

**Table 1.** Outcome definitions and source variables.

| **Outcome** | **Definition** | **Denominator** | **Variables (women; men)** |
|---|---|---|---|
| Snakebite | Reported being bitten by a snake in the 12 months preceding the interview | All respondents | s1112t; sm816o |
| Sought care | Sought care after the bite | Respondents bitten | s1112u; sm816p |
| Formal facility use | Care sought at a public, private or faith-based health facility | Respondents bitten | s1112v; sm816q |
| Antivenom receipt | Reported being given snake antivenom | Respondents who sought care | s1112w; sm816r |

The source of care was classified as a public facility, private facility, faith-based facility, pharmacy or patent medicine vendor, friend or relative, or other. Pharmacies and patent medicine vendors were not classified as formal health facilities. The question regarding antivenom was asked only of respondents who sought care. As a secondary measure, antivenom receipt was also estimated among all respondents bitten, with those who did not seek care classified as not having received it.

### Explanatory variables

These variables included sex, age group, place of residence, geopolitical zone, state, educational attainment, household wealth quintile, occupation, health insurance coverage, and at least weekly exposure to newspapers, radio or television. Occupation was categorised as not working, professional or clerical, sales or services, agriculture, and manual or other.

### Statistical analysis

All analyses were conducted in R version 4.3.3 [25] using the survey package version 4.2-1 for design-based estimation [26], haven 2.5.4 and dplyr 1.1.4 for data management, and car 3.1-2 for collinearity diagnostics [27]. The complete analysis code is provided in S1 File.

The study is cross-sectional, and every comparison is between independent respondents (between-subjects); each respondent contributed a single observation. All estimates accounted for the complex sample design by applying the individual sample weight (v005/1,000,000), using the cluster as the primary sampling unit (v021) and the sampling stratum (v022), and estimating variances using Taylor-series linearisation. Strata with a single cluster in a subpopulation were centred at the overall mean. Estimates for respondents bitten and for care-seekers were obtained by domain estimation within the full design rather than by deleting records. Because men were interviewed in one-third of households, men’s weights were multiplied by three for pooled estimates so that each sex contributed in proportion to its population; sex-specific estimates used the original weights. The design provided 1,306 degrees of freedom (1,380 clusters minus 74 strata) for t and F reference distributions.

Proportions are presented as weighted percentages with 95% confidence intervals, together with unweighted numerators and denominators. Confidence intervals were calculated on the logit scale and back-transformed, because many proportions lay close to 0% (snakebite prevalence below 1%) or 100% (antivenom receipt above 90% in some groups), where symmetric Wald intervals can extend beyond the possible range and have poor coverage. No other variable was transformed. Differences in prevalence across categories of each characteristic were tested with the Rao–Scott second-order corrected chi-square test, reported as an F statistic with design-adjusted degrees of freedom [28].

Factors associated with each outcome were estimated with survey-weighted logistic regression (quasibinomial family) and reported as adjusted odds ratios (AORs) with 95% confidence intervals. Explanatory variables were chosen in advance based on the literature and entered simultaneously; no stepwise or other data-driven variable selection was used. The snakebite model included sex, age group, residence, geopolitical zone, education, wealth quintile, occupation, health insurance and media exposure. Because the care outcomes had few events (104 respondents using a formal facility and 38 care-seekers not receiving antivenom), these models were specified with fewer parameters to limit overfitting. The facility model included sex, age (continuous, per 10 years), residence, wealth in three groups (poorest 40%, middle 20%, richest 40%), any education and zone; the antivenom model included sex, residence, wealth in three groups, treatment at a formal facility and north–south residence. The overall association of each multi-category variable was assessed with a design-based Wald F test. A sex-by-residence interaction was tested in the snakebite model and described with sex-specific models; no other interactions were tested.

Collinearity was assessed with generalised variance inflation factors scaled as GVIF^(1/(2df)), which allows comparison across variables with different numbers of categories [29]; values below 2.24, equivalent to a variance inflation factor of 5, were taken to indicate acceptable collinearity. Model calibration was assessed with the Archer–Lemeshow F-adjusted goodness-of-fit test for survey data [30], using deciles of predicted risk (five groups for the antivenom model, in which deciles could not be formed), and explained variation with Nagelkerke pseudo-R². All explanatory variables were categorical except age, which was bounded by the survey’s eligibility criteria, so no observations were treated as outliers or excluded. Full results of every regression model, including coefficients, standard errors, test statistics, p-values, confidence intervals and goodness-of-fit statistics, are provided in S2 Table.

Absolute inequalities were estimated as differences in weighted percentages, with confidence intervals from design-based linear contrasts, and relative inequalities as prevalence ratios from survey-weighted log-link quasi-Poisson models, comparing the richest with the poorest wealth quintile and urban with rural residents. Sensitivity analyses restricted both sexes to ages 15–49 years, weighted women and men equally, and applied a stricter formal-facility definition that excluded private doctors and other private medical sources.

All tests were two-sided with a significance level (α) of 0.05. Exact p-values are reported, except that values below 0.001 are given as p < 0.001. No correction for multiple comparisons was applied, because the analyses addressed a small number of pre-specified objectives, emphasis is placed on effect sizes and confidence intervals rather than on individual tests, and findings are interpreted as patterns across related estimates; isolated p-values near 0.05 should be read with this in mind.

## Results

### Prevalence of snakebite

Among the 51,254 respondents, 301 reported having experienced a snakebite (164 women and 137 men), corresponding to a weighted prevalence of 0.67% (95% CI: 0.57–0.79). Prevalence was 0.36% among women and 1.00% among men (Table 2).

**Table 2.** Weighted prevalence of self-reported snakebite by background characteristics, NDHS 2024.

| **Characteristic** | **n (bitten)** | **All, % (95% CI)** | **Women, % (95% CI)** | **Men, % (95% CI)** |
|---|---|---|---|---|
| Total | 51,254 (301) | 0.67 (0.57–0.79) | 0.36 (0.30–0.44) | 1.00 (0.81–1.23) |
| Age (years) |  |  |  |  |
| 15–24 | 18,451 (80) | 0.51 (0.38–0.68) | 0.33 (0.24–0.46) | 0.75 (0.49–1.13) |
| 25–34 | 14,813 (89) | 0.68 (0.50–0.92) | 0.33 (0.23–0.47) | 1.16 (0.78–1.72) |
| 35–49 | 16,662 (115) | 0.75 (0.58–0.98) | 0.44 (0.34–0.57) | 1.05 (0.74–1.49) |
| 50–59 (men only) | 1,328 (17) | 1.18 (0.70–1.97) |  | 1.18 (0.70–1.97) |
| Residence |  |  |  |  |
| Urban | 24,880 (79) | 0.33 (0.24–0.45) | 0.29 (0.21–0.39) | 0.38 (0.23–0.62) |
| Rural | 26,374 (222) | 0.99 (0.82–1.21) | 0.44 (0.34–0.56) | 1.60 (1.26–2.03) |
| Zone |  |  |  |  |
| North Central | 10,156 (77) | 1.00 (0.73–1.38) | 0.33 (0.21–0.50) | 1.68 (1.16–2.42) |
| North East | 8,206 (76) | 1.10 (0.78–1.55) | 0.45 (0.29–0.72) | 1.82 (1.21–2.73) |
| North West | 12,286 (57) | 0.58 (0.41–0.82) | 0.29 (0.18–0.45) | 0.89 (0.57–1.39) |
| South East | 6,587 (21) | 0.33 (0.19–0.57) | 0.31 (0.17–0.56) | 0.34 (0.14–0.85) |
| South South | 7,295 (46) | 0.49 (0.34–0.72) | 0.64 (0.44–0.95) | 0.33 (0.14–0.75) |
| South West | 6,724 (24) | 0.31 (0.20–0.48) | 0.30 (0.18–0.49) | 0.32 (0.16–0.66) |
| Education |  |  |  |  |
| None | 14,781 (117) | 0.98 (0.75–1.26) | 0.35 (0.25–0.50) | 1.96 (1.44–2.66) |
| Primary | 5,747 (48) | 0.74 (0.52–1.04) | 0.67 (0.42–1.07) | 0.80 (0.48–1.34) |
| Secondary | 22,370 (102) | 0.50 (0.38–0.66) | 0.32 (0.23–0.42) | 0.69 (0.47–1.00) |
| Higher | 8,356 (34) | 0.53 (0.33–0.83) | 0.29 (0.17–0.52) | 0.69 (0.39–1.22) |
| Wealth quintile |  |  |  |  |
| Poorest | 9,032 (90) | 1.08 (0.79–1.48) | 0.44 (0.29–0.66) | 1.81 (1.25–2.62) |
| Poorer | 8,478 (69) | 0.95 (0.67–1.33) | 0.34 (0.22–0.51) | 1.65 (1.11–2.44) |
| Middle | 10,105 (69) | 0.81 (0.60–1.09) | 0.52 (0.36–0.77) | 1.13 (0.75–1.70) |
| Richer | 11,747 (45) | 0.50 (0.33–0.75) | 0.35 (0.23–0.52) | 0.65 (0.36–1.18) |
| Richest | 11,892 (28) | 0.20 (0.13–0.32) | 0.20 (0.12–0.33) | 0.20 (0.10–0.42) |
| Occupation |  |  |  |  |
| Not working | 15,814 (52) | 0.36 (0.23–0.58) | 0.26 (0.19–0.37) | 0.72 (0.28–1.85) |
| Professional or clerical | 4,979 (18) | 0.42 (0.24–0.73) | 0.39 (0.21–0.73) | 0.43 (0.20–0.95) |
| Sales or services | 18,668 (103) | 0.61 (0.46–0.81) | 0.41 (0.30–0.56) | 0.93 (0.60–1.44) |
| Agriculture | 8,235 (103) | 1.34 (1.04–1.74) | 0.48 (0.32–0.73) | 1.62 (1.23–2.14) |
| Manual or other | 3,558 (25) | 0.56 (0.33–0.95) | 0.48 (0.24–0.95) | 0.58 (0.31–1.10) |

n is the unweighted number of respondents, with the unweighted number bitten in brackets. Percentages are weighted. CI, confidence interval.

Prevalence was three times higher in rural than in urban areas, highest in the North East and North Central zones, and declined steadily from the poorest to the wealthiest quintile. All differences in Table 2 were statistically significant in the pooled sample (Rao–Scott tests: sex, F(1.00, 1306) = 52.67; residence, F(1.00, 1306) = 39.93; zone, F(4.27, 5573) = 7.18; wealth, F(3.78, 4936) = 9.65; occupation, F(3.94, 5151) = 10.87; all p < 0.001; education, F(2.87, 3749) = 5.32, p = 0.001; age, F(2.96, 3860) = 3.02, p = 0.029).

These gradients were driven primarily by men. Among men, prevalence reached 1.60% in rural areas, 1.82% in the North East, and 1.96% among those with no education. Among women, differences by residence, zone, and wealth were smaller.

Prevalence was highest in Kogi (2.57%; 95% CI 1.54–4.26), Nasarawa (2.12%; 1.34–3.34) and Taraba (2.12%; 0.93–4.76), and no bites were reported in Sokoto. State estimates are imprecise, as 26 of the 36 states and the Federal Capital Territory had fewer than 10 respondents bitten (S1 Table).

Among all respondents who were bitten, 72% were men, 76% resided in rural areas, 81% lived in the three northern zones, and 53% belonged to the two lowest wealth quintiles.

### Care after the bite

Among the 301 respondents bitten, 64.6% sought care (Table 3), with no difference between women and men (F(1, 168) = 0.00, p = 0.95). Less than half of those who sought care attended a formal health facility. One-third reported attending a public facility, while half identified a friend or relative or another unspecified source. Consequently, only 29.1% of all respondents who had been bitten attended a formal health facility.

**Table 3.** Care-seeking, source of care and antivenom receipt after snakebite.

| **Indicator** | **Unweighted n/N (denominator)** | **Weighted % (95% CI)** |
|---|---|---|
| Sought care after the bite | 201/301 (bitten) | 64.6 (57.0–71.5) |
| Used a formal health facility | 104/301 (bitten) | 29.1 (23.1–36.0) |
| Received antivenom | 163/301 (bitten) | 50.2 (42.0–58.4) |
| Used a formal health facility | 104/201 (sought care) | 45.1 (36.1–54.5) |
| Received antivenom | 163/201 (sought care) | 77.8 (67.5–85.5) |
| Received antivenom, treated at a formal facility | 99/104 (sought care at a facility) | 92.3 (80.8–97.2) |
| Received antivenom, treated elsewhere | 64/97 (sought care elsewhere) | 65.8 (50.0–78.8) |
| Source of care | N = 201 (sought care) |  |
| Public facility | 82/201 | 32.9 (24.8–42.2) |
| Private facility | 18/201 | 9.7 (5.5–16.5) |
| Faith-based facility | 4/201 | 2.5 (0.6–9.5) |
| Pharmacy or patent medicine vendor | 5/201 | 4.1 (1.2–13.0) |
| Friend or relative | 53/201 | 29.8 (20.7–40.7) |
| Other | 39/201 | 21.0 (13.7–30.8) |

Percentages are weighted; numerators and denominators are unweighted counts. CI, confidence interval.

Among the 201 respondents who sought care, 77.8% reported receiving antivenom. This proportion was 92.3% (99/104) among those treated at a formal facility and 65.8% (64/97) among those treated elsewhere (F(1, 102) = 10.72, p = 0.001). With respondents who did not seek care classified as untreated, 50.2% of all those bitten received antivenom, and 26.9% (95% CI 21.1–33.7) were both treated at a formal facility and given antivenom.

### Factors associated with snakebite

After adjustment, men had 2.6 times the odds of snakebite compared with women, while rural residents had twice the odds of urban residents (Table 4). Respondents in the wealthiest quintile had 64% lower odds than those in the poorest quintile. Compared with the North Central zone, the odds were lower in the North West and South East zones. Age, education, occupation, health insurance, and media exposure were not independently associated with snakebite. The crude excess odds among agricultural workers were attenuated after adjustment for sex, residence, and wealth. The association between rural residence and snakebite differed by sex (interaction F(1, 1282) = 7.30, p = 0.007): in sex-specific models, the AOR was 2.57 (95% CI 1.46–4.51) among men and 1.66 (1.05–2.65) among women. Collinearity was low (maximum scaled GVIF 1.65). The Archer–Lemeshow test indicated statistically significant lack of fit (F(9, 1297) = 2.97, p = 0.002), but with more than 51,000 respondents the test detects very small departures: observed and expected prevalence differed by no more than 0.25 percentage points in any decile of predicted risk. The model explained little of the variation in an outcome this rare (Nagelkerke pseudo-R² = 0.005), consistent with its purpose of estimating associations rather than predicting individual bites. Full model output is given in S2 Table.

**Table 4.** Factors associated with self-reported snakebite: survey-weighted logistic regression (n = 51,254; 301 bitten)

| **Characteristic** | **AOR (95% CI)** | **p value** |
|---|---|---|
| Sex (reference: women) |  |  |
| Men | 2.64 (1.78–3.91) | <0.001 |
| Age (reference: 15–24) |  |  |
| 25–34 | 1.24 (0.80–1.90) | 0.34 |
| 35–49 | 1.29 (0.86–1.96) | 0.22 |
| 50–59 | 1.37 (0.77–2.46) | 0.29 |
| Residence (reference: urban) |  |  |
| Rural | 2.14 (1.47–3.12) | <0.001 |
| Zone (reference: North Central) |  |  |
| North East | 1.02 (0.62–1.70) | 0.93 |
| North West | 0.49 (0.30–0.81) | 0.005 |
| South East | 0.45 (0.23–0.88) | 0.019 |
| South South | 0.87 (0.52–1.47) | 0.61 |
| South West | 0.70 (0.38–1.29) | 0.26 |
| Education (reference: none) |  |  |
| Primary | 0.77 (0.49–1.21) | 0.26 |
| Secondary | 0.71 (0.43–1.17) | 0.18 |
| Higher | 0.90 (0.44–1.85) | 0.77 |
| Wealth quintile (reference: poorest) |  |  |
| Poorer | 0.96 (0.60–1.53) | 0.86 |
| Middle | 1.04 (0.63–1.71) | 0.88 |
| Richer | 0.83 (0.43–1.58) | 0.56 |
| Richest | 0.36 (0.17–0.76) | 0.008 |
| Occupation (reference: not working) |  |  |
| Professional or clerical | 1.13 (0.46–2.76) | 0.79 |
| Sales or services | 1.60 (0.89–2.90) | 0.12 |
| Agriculture | 1.53 (0.77–3.02) | 0.22 |
| Manual or other | 1.06 (0.48–2.37) | 0.88 |
| Health insurance (reference: none) |  |  |
| Insured | 1.23 (0.44–3.41) | 0.70 |
| Media exposure (reference: less than weekly) |  |  |
| At least weekly | 1.02 (0.70–1.49) | 0.92 |

Joint Wald tests: zone F(5, 1283) = 3.21, p = 0.007; wealth F(4, 1283) = 2.97, p = 0.019; age F(3, 1283) = 0.70, p = 0.55; education F(3, 1283) = 0.85, p = 0.46; occupation F(4, 1283) = 1.08, p = 0.37. AOR, adjusted odds ratio; CI, confidence interval.

### Factors associated with formal facility use and antivenom receipt

Geopolitical zone was the only factor associated with formal facility use among respondents bitten (F(5, 157) = 4.87, p < 0.001; Table 5). Facility use was 16.8% in the North East, 23.1% in the North West and 64.5% in the South West; the South East estimate (10.8%) rests on 21 respondents and is unreliable. Sex, age, residence, wealth, and education were not independently associated with formal facility use. The model showed adequate fit (Archer– Lemeshow F(9, 159) = 1.04, p = 0.41) and low collinearity (maximum scaled GVIF 1.30).

**Table 5.** Factors associated with formal facility use and antivenom receipt: survey-weighted logistic regression.

| **Characteristic** | **Formal facility use among bitten (n = 301), AOR (95% CI)** | **Antivenom among care-seekers (n = 201), AOR (95% CI)** |
|---|---|---|
| Men (reference: women) | 0.87 (0.42–1.77) | 0.20 (0.06–0.74) |
| Age, per 10 years | 0.99 (0.73–1.35) | Not included |
| Rural (reference: urban) | 2.29 (0.91–5.74) | 0.26 (0.06–1.12) |
| Middle 20% wealth (reference: poorest 40%) | 1.37 (0.57–3.31) | 1.90 (0.40–9.03) |
| Richest 40% wealth | 1.58 (0.57–4.43) | 1.39 (0.28–6.79) |
| Any education (reference: none) | 1.00 (0.45–2.26) | Not included |
| North East (reference: North Central) | 0.35 (0.14–0.86) | Not included |
| North West | 0.49 (0.19–1.25) | Not included |
| South East | 0.17 (0.05–0.63) | Not included |
| South South | 0.87 (0.25–3.06) | Not included |
| South West | 3.32 (1.02–10.82) | Not included |
| Northern zones (reference: southern zones) | Not included | 7.87 (1.68–36.78) |
| Treated at a formal facility (reference: elsewhere) | Not applicable | 9.80 (3.19–30.13) |

Estimates for sex and region in the antivenom model rest on 38 care-seekers who did not receive antivenom and are not interpreted. AOR, adjusted odds ratio; CI, confidence interval.

Among care-seekers, treatment at a formal facility was strongly associated with receiving antivenom (AOR 9.80). This model rests on only 38 care-seekers who did not receive antivenom and showed lack of fit (Archer–Lemeshow F(4, 98) = 4.05, p = 0.004); its estimates for sex and region changed substantially in an unweighted sensitivity analysis and are not interpreted, whereas the facility effect was stable (unweighted odds ratio 11.6).

### Inequalities in formal facility use and antivenom receipt

Formal facility use was 28.8 percentage points higher in the richest quintile than in the poorest quintile, corresponding to a ratio of 2.41 (Table 6). This was the only inequality to reach statistical significance, and the richest quintile contained only 28 respondents bitten. Facility use did not differ between urban and rural residents, and differences in wealth and residence in antivenom receipt did not reach statistical significance.

**Table 6.** Wealth and urban–rural inequalities among respondents reporting snakebite.

| **Outcome and comparison** | **Advantaged group, % (n/N)** | **Disadvantaged group, % (n/N)** | **Absolute difference, points (95% CI)** | **Ratio (95% CI)** |
|---|---|---|---|---|
| Formal facility use: richest vs poorest | 49.3 (14/28) | 20.5 (33/90) | 28.8 (4.6 to 53.0) | 2.41 (1.27–4.57) |
| Formal facility use: urban vs rural | 26.5 (29/79) | 30.0 (75/222) | −3.5 (−17.4 to 10.4) | 0.88 (0.53–1.47) |
| Antivenom among care-seekers: richest vs poorest | 89.9 (16/18) | 74.2 (54/67) | 15.7 (−6.3 to 37.6) | 1.21 (0.92–1.60) |
| Antivenom among care-seekers: urban vs rural | 87.3 (48/55) | 74.3 (115/146) | 13.0 (−2.2 to 28.3) | 1.18 (0.97–1.43) |
| Antivenom among all bitten: richest vs poorest | 54.6 (16/28) | 53.7 (54/90) | 1.0 (−25.9 to 27.8) | 1.02 (0.62–1.68) |
| Antivenom among all bitten: urban vs rural | 63.0 (48/79) | 46.2 (115/222) | 16.9 (−0.1 to 33.8) | 1.36 (1.00–1.85) |

Advantaged groups are the richest quintile and urban residents; disadvantaged groups are the poorest quintile and rural residents. Ratios compare the advantaged with the disadvantaged group. Numerators and denominators are unweighted counts. Full model output is in S2 Table. CI, confidence interval.

### Sensitivity analyses

Findings were robust across age ranges, pooling methods, and facility definitions (Table 7). Restricting both sexes to ages 15–49 excluded 1,328 men and 17 of 301 bites. Pooled prevalence was 0.64%–0.67%, and formal facility use 27.9%–29.1%; under the stricter definition, use was 24.0%–25.8%. Adjusted odds ratios for sex, residence, and wealth retained their direction and significance.

**Table 7.** Sensitivity of the main estimates to age range and pooling method.

| **Estimate** | **Main analysis: all respondents, men's weights × 3** | **Ages 15–49, men's weights × 3** | **Ages 15–49, sexes weighted equally** |
|---|---|---|---|
| Respondents (bitten) | 51,254 (301) | 49,926 (284) | 49,926 (284) |
| Prevalence of snakebite, % | 0.67 (0.57–0.79) | 0.64 (0.54–0.76) | 0.67 (0.56–0.80) |
| Sought care, % of bitten | 64.6 (57.0–71.5) | 65.1 (56.9–72.5) | 65.2 (56.7–72.7) |
| Formal facility use, % of bitten | 29.1 (23.1–36.0) | 28.0 (21.8–35.2) | 27.9 (21.5–35.2) |
| Formal facility use, strict definition, % of bitten | 25.8 (20.2–32.4) | 24.4 (18.7–31.2) | 24.0 (18.2–31.0) |
| Antivenom, % of care-seekers | 77.8 (67.5–85.5) | 75.8 (64.9–84.2) | 75.1 (63.8–83.8) |
| AOR, men vs women | 2.64 (1.78–3.91) | 2.58 (1.73–3.85) | 2.60 (1.73–3.92) |
| AOR, rural vs urban | 2.14 (1.47–3.12) | 1.96 (1.34–2.85) | 1.98 (1.34–2.93) |
| AOR, richest vs poorest quintile | 0.36 (0.17–0.76) | 0.28 (0.13–0.60) | 0.28 (0.13–0.60) |

Values are weighted estimates with 95% confidence intervals. The strict definition excludes private doctors and other private medical sources. AOR, adjusted odds ratio.

## Discussion

Approximately seven per 1,000 Nigerian adults reported a snakebite in the preceding 12 months, and the burden fell disproportionately on men, rural residents and the poorest households of the northern zones. Most victims sought some form of care, but fewer than one in three reached a formal health facility, and it was facility use, not care-seeking itself, that separated victims by wealth and geography. The principal constraint on snakebite care in Nigeria therefore appears to lie between the decision to seek help and arrival at a facility able to treat, rather than in what happens once a victim arrives. These findings confirm the expected concentration of snakebite among rural, poorer men and the expected wealth gradient in facility use, and they favour a supply-side over a purely demand-side explanation for the shortfall in formal care, as the following sections argue.

### Who is bitten

The profile of victims is consistent with clinical and community studies: snakebite disproportionately affects people who are rural, poor and of working age, and men are bitten more often than women [1,12–14,18]. The higher prevalence in the North East and North Central zones matches areas long recognised as Nigeria’s snakebite belt and global vulnerability maps [7,8]. Rural residence raised the odds of a bite 2.6-fold among men but 1.7-fold among women, although both share the same environments. If exposure were determined solely by where people live, the rural effect would be similar for both sexes; the difference suggests that activities such as fieldwork, herding and movement after dark matter more than habitat alone.

Agricultural work had the highest crude prevalence, but the association weakened after adjustment, indicating that sex, rural residence and poverty account for much of the occupational risk. The survey records current main occupation in broad categories, which excludes seasonal farming or the cultivation most rural households undertake alongside other work, and it is strongly correlated with sex, residence and wealth. A study exploring occupational exposure would need activity-based questions rather than a single job title.

### What a household survey adds

Nigeria’s national snakebite figures rest on hospital records, specialist treatment centres and expert elicitation, all of which begin with the patient who arrives. Studies comparing community and facility data have found substantial under-reporting [9–11]. Our results show the same gap from the other end of the pathway: more than a third of victims sought no care, and only 29% reached the formal sector that generates routine statistics, so surveillance built on facility attendance would be expected to observe fewer than one bite in three. Even the household estimate is a minimum, because the survey excluded children and adults outside the eligible ages and could not include people who died from their bites [5,6].

### Where the pathway breaks

Reaching effective treatment requires three steps in sequence: a decision to seek care, arrival at a facility able to treat, and administration of antivenom [1,31]. Our data locate the failure at the second step (arrival at a facility able to treat). Help-seeking itself was widespread, as in community studies elsewhere in Africa [12–14], but less than half of those who sought care went to a public, private or faith-based facility, and the largest single alternative was a friend or relative. Reliance on traditional and informal care after snakebite is well documented in Africa and Asia and is shaped by cost, distance, trust and beliefs about what hospitals can offer [12,15–17]. Because delay in reaching effective treatment is the main avoidable cause of death and disability [1], this step is where intervention is most likely to pay off.

Facility use varied widely between zones. The North East, with the highest reported prevalence, had among the lowest facility use, whereas the South West, with the lowest prevalence, had the highest. Supply-side evidence makes this pattern intelligible rather than paradoxical. Facility readiness for snakebite across sub-Saharan Africa is uneven, with antivenom frequently out of stock and staff often untrained [20,22,23], and a multicentre study in northern Nigeria found substantial gaps in clinicians’ knowledge of snakebite first aid and management [32]. Where a facility cannot reliably treat a bite, travelling to it is a poor use of scarce time and money, and informal care becomes a reasonable choice rather than a failure of understanding. Geopolitical zone was the only characteristic associated with facility use after adjustment, which suggests that what varies across Nigeria is the health system and the treatment norms around it rather than the attributes of individual victims. Consistent with this, urban and rural victims were equally likely to reach a facility, so physical distance alone does not explain the shortfall, and interventions built only on proximity or transport are unlikely to close it.

### Poverty and access to care

The wealth gradient in being bitten was steep: the richest quintile had roughly a third of the odds of the poorest. Vulnerability mapping has repeatedly placed the highest-risk populations in poor rural communities with weak access to care [7], and our data agree. The cross-sectional design cannot separate the two directions of this association. Poverty plausibly raises exposure through housing, footwear and agricultural labour, while snakebite deepens poverty through treatment costs, lost work and permanent disability [18,19]; both mechanisms are likely at work.

Wealth also shaped what happened after a bite. Victims in the richest quintile were more than twice as likely as those in the poorest to use a formal facility, so poorer households carry a double burden: they are bitten more often and reach formal care less often, consistent with the economic burden snakebite places on rural households [18,19]. The wealth and residence gaps in antivenom receipt were not statistically significant, but with 301 victims the study could detect only large differences, and these null findings do not show that inequalities are absent.

### Interpreting the antivenom findings

Nine in ten care-seekers treated at a formal facility reported receiving antivenom. This is encouraging given the well-described problems of antivenom price, supply and quality in sub-Saharan Africa [19–22], but it should be interpreted with caution. Antivenom receipt was self-reported, and two-thirds of care-seekers treated outside a formal facility also reported receiving it; some respondents probably counted traditional or other remedies as antivenom, so the true proportion is likely lower. The survey also cannot show whether the product was appropriate, adequately dosed or given in time. Self-reported receipt is therefore an unreliable household-survey indicator unless it is paired with a product prompt or questions about where and how treatment was given. The more defensible figure is the proportion of all victims who both reached a facility and reported receiving antivenom, and even this may be optimistic given documented stockouts [20,22] and the possibility that victims travel selectively to facilities known to hold supplies. Reaching a healthcare facility was by far the strongest correlate of antivenom receipt, once again indicating that the primary gap occurs before patients arrive at the facility.

### Strengths and limitations

The study used a large, nationally representative sample with a high response rate, standard measures of socioeconomic position, and methods that account for the survey design.

Limitations include the following:

- **Self-report.** Bites, care and antivenom were reported by respondents without clinical confirmation, and the survey did not distinguish envenoming from dry or non-venomous bites.
- **Recall period.** Although the snakebite item specifies a 12-month recall period, interviewer adherence cannot be verified, recall may be imperfect, and episodes are not counted; thus, the estimate reflects period prevalence, not incidence.
- **Coverage gaps.** Insecurity prevented surveying 20 clusters, half in Zamfara and all in the high-burden north. This causes the northern burden to be underestimated.
- **Survivors only.** Fatal bites are not captured, so the burden is underestimated and care-seeking among survivors may be overstated.
- **Age range.** Children, who suffer disproportionately severe envenoming, fall outside the survey’s age range.
- **Small numbers.** Analyses of care rest on 301 victims and state estimates on far fewer, so confidence intervals are wide and the facility and antivenom models are exploratory.
- **Skip pattern.** Antivenom was asked only of those who sought care.
- **Cross-sectional design and pooling.** Associations are not causal, and pooled estimates rely on rescaling men’s weights to reflect the men’s subsample, although sensitivity analyses with other specifications gave similar results.

### Implications

For policy, these findings shift the emphasis of the WHO strategy in this setting [3,4]. Community engagement should focus not on persuading people to seek care (though they largely seek informal care), but mostly on directing them to facilities that stock antivenom. Informal providers should be treated as potential referral partners, as research done in Ghana suggests this approach is feasible [16]. Antivenom supplies and clinician training should be prioritised in the North East and North Central zones, where need is greatest, and facility utilisation is lowest [20,22,32]. Since findings suggest that costs deter the poorest individuals from seeking care, exemptions from user fees for snakebite treatment or coverage through health insurance warrant consideration alongside supply-side measures [19,21].

For research and surveillance, the snakebite module should be retained in future NDHS rounds and strengthened with a count of bite episodes, questions covering children, time from bite to treatment, and a validated antivenom probe. Adopted across countries, such a module would supply the population denominators that global burden estimates currently lack [2,5,6,8,31], and would allow progress towards the 2030 target to be measured in the community rather than inferred from the facilities that most victims never reach.

## Conclusions

Snakebite in Nigeria is most common among men, rural residents and in poorer households, with prevalence highest in the North East and North Central zones. Most victims seek some form of care, but less than one in three reach a formal health facility, and the poorest are the least likely to do so. Meeting the WHO 2030 target will depend on bringing victims to facilities that stock antivenom and sustaining population-based measurement.

## Data Availability

The data underlying this study are third-party data owned by The DHS Program and are not owned or held by the authors. They are publicly available, free of charge, to registered users at https://dhsprogram.com/data/available-datasets.cfm. The authors applied to The DHS Program, which approved this study for data access, and received no special access privileges. The specific files used were the 2024 Nigeria Demographic and Health Survey women's individual recode (NGIR8BFL) and men's recode (NGMR8BFL). The Ethics and Research Committee University of Port Harcourt Teaching Hospital, Rivers State, Nigeria granted ethical exemption(NHREC/UPTHHREC/03/2023

## Acknowledgments

We thank the DHS Program for access to the 2024 Nigeria Demographic and Health Survey data, and the women and men who gave their time to be interviewed.

## Supporting information

**S1 Table. Weighted prevalence of self-reported snakebite by state, Nigeria, 2023–24.** Weighted percentages with 95% confidence intervals for all 36 states and the Federal Capital Territory.

**S2 Table. Full results of all regression models.** Coefficients, standard errors, t-statistics, p-values, odds or prevalence ratios with 95% confidence intervals, residual degrees of freedom and goodness-of-fit statistics for the twelve models reported in the study.

**S1 Checklist. STROBE checklist for cross-sectional studies**

